# Estimating true prevalence and identifying climate drivers of intestinal parasites in Madagascar

**DOI:** 10.64898/2026.12.09.26370059

**Authors:** Rebecca Bowers, Giacomo De Nicola, A. K. Symphonia Razafinimanana, H. Ando Miharifetra, Lethicia Lydia Yasmine, A. R. Orieux Tovotsimihefo, Christopher D. Golden

## Abstract

Prevalence of intestinal parasites in Madagascar is understood to be high, yet is poorly characterized. Clinics record only a fraction of infections, and little is known about species composition or its link to climate. Here we combine records from 2,538 clinics, which cover the whole country but report only generic intestinal parasite cases, with locally representative surveys, WHO endemicity tiers, and climate data to recover species-specific prevalence in every district. We estimate that about 10 million people are infected, roughly 67 times the number diagnosed in clinics each year. Species show diverging associations with climate: prevalence of the major soil-transmitted helminths rises with moisture, while *Hymenolepis nana* prevalence falls. Calibrated clinic rates could serve as a tool for routine surveillance, identify areas of particular need, and inform a targeted, climate-responsive approach to treatment.

## 1 Introduction

Intestinal parasitic infections can cause malnutrition, stunting, anemia, diarrhea, and immune dysfunction ^1–3^. The burden of parasitic infection is especially high in tropical sub-Saharan Africa, where soil-transmitted helminth (STH) infection is the leading contributor to loss of disability-adjusted life years among neglected tropical diseases ^4,5^. In Madagascar, intestinal parasites are highly endemic, with surveys reporting *Ascaris lumbricoides* and *Trichuris trichiura* prevalence above 70% in some regions^6^. Despite this, the number of people with intestinal parasites nationwide, and the infecting species, remain unknown.

Although cross-sectional studies have found high prevalence of intestinal parasites in Madagascar, the case rate reported by clinics is far lower^7^. This is partly because many cases of intestinal parasites are mild and do not prompt individuals to seek care, though other factors such as distance to a clinic have been shown to reduce care-seeking^1,8^. High prevalence going undetected in clinical settings may lead to underinvestment in disease control or early cessation of treatment programs ^9^. In Madagascar, the gap between clinic-reported cases and true prevalence has not been quantified at the national scale.

Clinic records report intestinal parasites as a single category, so the species breakdown of this burden is unknown at the national level. Local surveys suggest it varies considerably across the country, with *T. trichiura* and *A. lumbricoides* dominating the share of infections in the eastern coast, and *Hymenolepis nana* more prevalent in the dry southwest ^10^. Existing intervention strategies to fight parasitic infection in Madagascar include the distribution of deworming medication and efforts to improve water, sanitation and hygiene (WaSH) ^10^. Since 2007, the Madagascar Ministry of Health, in collaboration with the World Health Organization (WHO), has supplied communities with preventive chemotherapy through annual and twice-annual interventions that target school-age children ^11–13^. The frequency of treatments is set by overall prevalence, regardless of which species dominate^11^. However, treatment recommendations change depending on the target species. For example, albendazole, the standard treatment against STHs, is highly effective against *A. lumbricoides*, but works poorly against *T. trichiura* and is not recommended as a treatment for *H. nana* ^14–16^. As such, species-specific prevalence estimates could inform more effective treatment interventions.

The environmental conditions that favor parasite survival differ by species^17–19^. STHs require moist soil to develop into an infective stage, but differences in development cycles exist between species. *A. lumbricoides* and *T. trichiura* develop in a protective egg within the soil and hatch once they are ingested by the host, while hookworm and *Strongyloides* larvae hatch in the soil and infect humans by direct penetration of the skin or ingestion ^17,20,21^. As a result, STHs are vulnerable to desiccation, and the exposed larvae of *Strongyloides* and hookworm are particularly sensitive to temperature extremes^17,22–25^. *H. nana*, a tapeworm, does not have a soil development stage, and its transmission usually occurs through fecal-oral contamination or through an intermediate host ^26,27^. *H. nana* has been reported to be more common in dry regions than in humid ones, though the environmental mechanism for this pattern is less clear^10^. A visual representation of intestinal parasitic worms and eggs is given in Figure 1.

**Figure 1:**
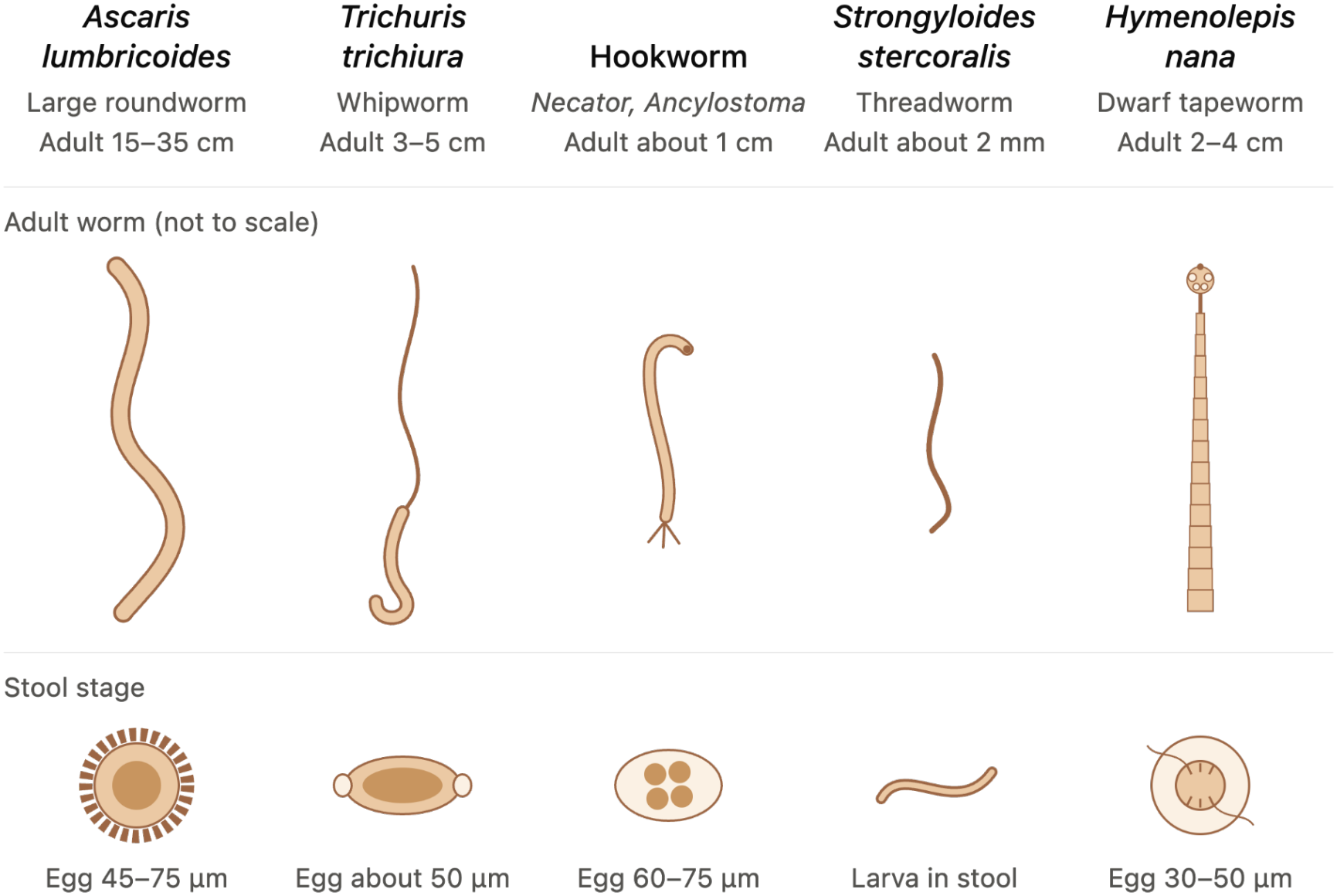
Representations of the five intestinal parasites investigated in this study in adult and stool stages.

Madagascar’s diverse geography gives rise to a wide range of climates: humid tropical in the east, temperate in the central highlands, dry tropical in the west and northwest, and semi-arid in the southwest ^28^. This climatic heterogeneity makes Madagascar well-suited to compare how different parasite species relate to climate. Previous studies have linked intestinal parasite prevalence to environmental conditions in Madagascar and across sub-Saharan Africa ^29,30^, but they focus on the main STHs. Whether species without a soil stage, such as *H. nana*, follow the same pattern has not been examined.

In this study, we calibrate clinic-reported rates of parasitic infection to match district-level STH endemicity tiers from the WHO Expanded Special Project for the Elimination of Neglected Tropical Diseases (ESPEN). The resulting calibration provides an estimate of overall parasitic infection prevalence across 114 districts nationwide. We then link community-based survey data with climate reanalysis data to assess whether infection with five parasites (*A. lumbricoides*, *T. trichiura*, hookworm, *Strongyloides* and *H. nana*) is associated with local climate. We use a climate similarity metric to allocate each district’s estimated prevalence among species, producing species-specific nationwide maps of estimated prevalence. We estimate that about 10 million people in Madagascar have an intestinal parasitic infection, roughly 67 times the number diagnosed in clinics each year. Species also show diverging associations with climate: prevalence of the major STHs is higher in wetter areas, while *H. nana* is most prevalent in the dry southwest. With these estimates, we discuss how calibrated clinic data could serve as a tool for routine surveillance and inform targeted treatments for parasitic infections in Madagascar, and how this approach could be extended to other parts of sub-Saharan Africa.

## 2 Results

### 2.1 Intestinal parasite burden and species prevalence vary geographically

ESPEN endemicity tiers indicate that STH prevalence was high across much of Madagascar, exceeding 50% in 50 of 114 districts, mostly along the east coast (Fig. 2B). While the incidence rate of clinic-reported cases was two orders of magnitude lower than ESPEN prevalence rates (Fig. 2B, C), both sources generally agreed on areas of high burden. The exception was in the south-central highlands, where clinic cases exceeded 100 cases per 10,000 annually, while ESPEN tiers were mostly low or moderate. The community surveys, covering 3,834 individuals in 31 communities across four of the five ecoregions (Fig. 2A), were consistent with ESPEN: aggregated at the district level, survey prevalence fell within the corresponding 2014 tier.

**Figure 2:**
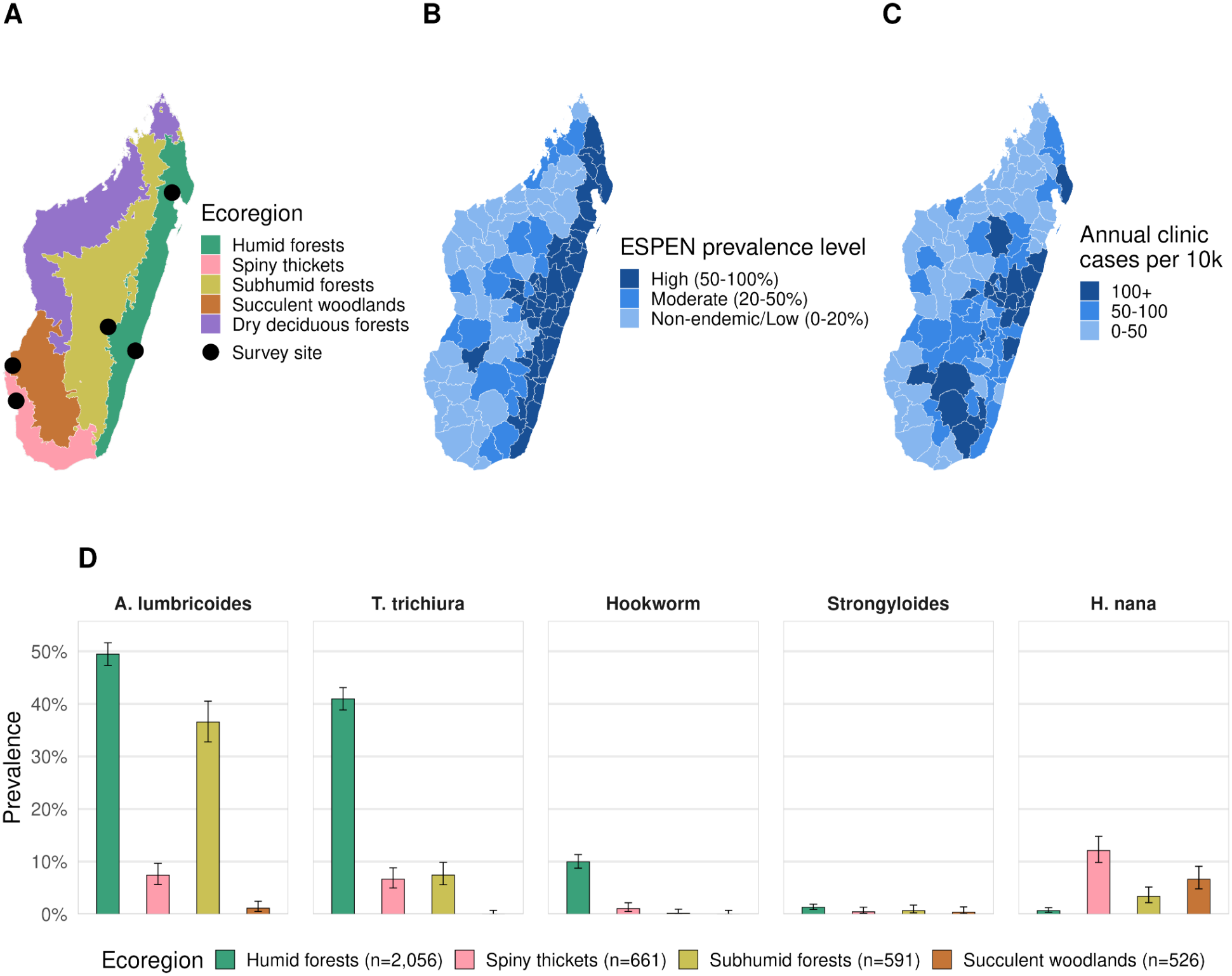
Parasite burden across Madagascar: Survey locations, prevalence level, clinic case rates, and species prevalence by ecoregion. (A) Ecoregion habitat types with designations of locations of survey regions (black dots); (B) District-level soil-transmitted helminth endemicity tier in 2014 from the Expanded Special Project for the Elimination of Neglected Tropical Diseases (ESPEN) portal; (C) District-level clinic-reported case rates (mean annual cases per 10,000, 2010–2014), binned to three tiers; (D) Survey-measured prevalence of the five intestinal parasites examined in this study: *A. lumbricoides*, *T. trichiura*, hookworm, *Strongyloides*, and *H. nana*, grouped by ecoregion with corresponding fill matching the ecoregion colors in (A).

Species composition differed sharply across ecoregions (Fig. 2D). Prevalence of all species except *H. nana* was highest in the eastern humid forests. *A. lumbricoides* was common in both humid (49.5%) and subhumid forests (36.5%), whereas *T. trichiura* was common only in the humid forests (41.0% vs 7.4%). Hookworm prevalence reached 10.0% in the humid forests and was *≤*1.1% elsewhere. *Strongyloides* prevalence was below 2% in every ecoregion. *H. nana* showed the opposite pattern to the major STHs, with prevalence highest in spiny thickets (12.1%, vs 7.4% for *A. lumbricoides* and 6.7% for *T. trichiura*) and the succulent woodlands (6.7%, vs *≤*1.1% for any STH), and lowest in the forest regions (*<*3.5%).

### 2.2 Species prevalence shows strong and diverging associations with climate variables

The regional differences in species composition seen in Fig. 2D closely followed Madagascar’s climate gradient (Fig. 3). Prevalence of the major STHs and *H. nana* showed opposite associations with moisture: Prevalence of *H. nana* was negatively correlated with precipitation (*ρ* = *−*0.83), relative humidity (*ρ* = *−*0.70) and soil moisture (*ρ* = *−*0.86), whereas prevalence of the major STHs was positively correlated with precipitation (0.65 *≤ ρ ≤* 0.75), relative humidity (0.55 *≤ ρ ≤* 0.77) and soil moisture (0.66 *≤ ρ ≤* 0.72). As the three moisture variables are highly collinear, these patterns reflect a single wet-dry gradient. Temperature was more weakly associated with prevalence: *A. lumbricoides* was the only species with a significant correlation (*ρ* = *−*0.57), with *|ρ| ≤* 0.32 for all others. Prevalence of *Strongyloides* was not significantly correlated with any climate variable (*|ρ| ≤* 0.27).

**Figure 3:**
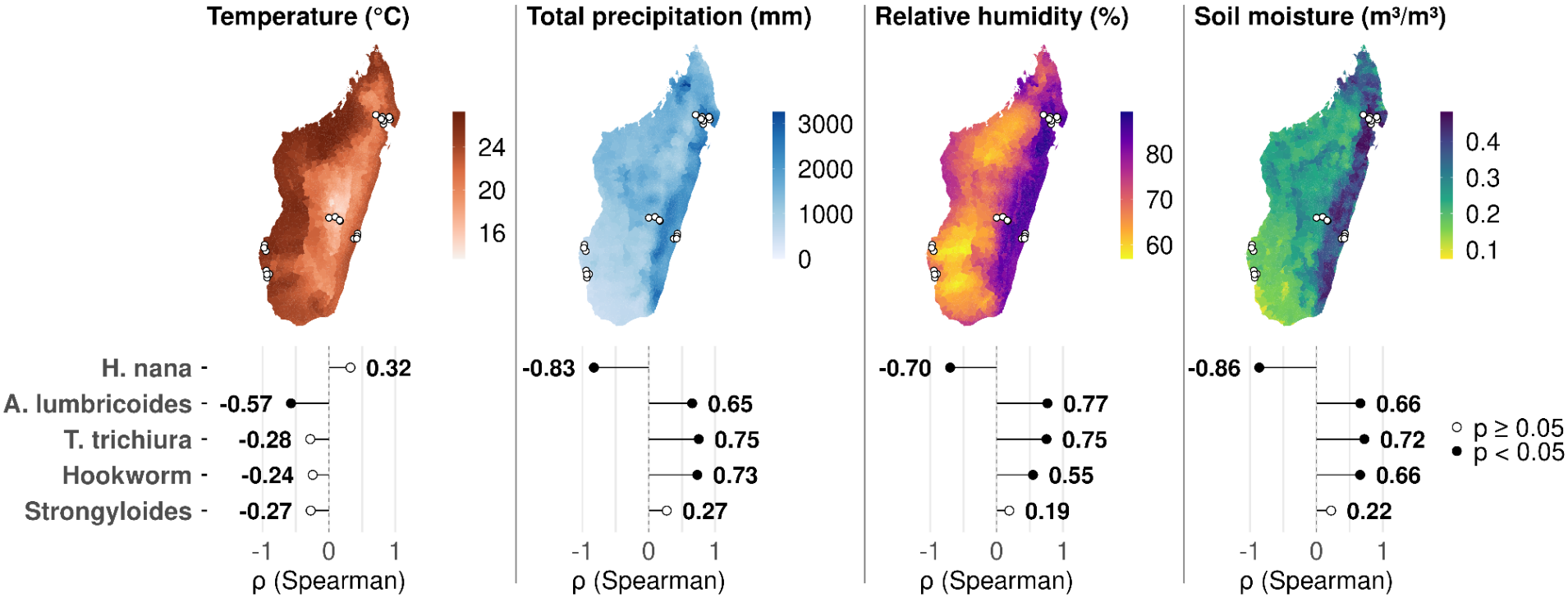
Associations between climate variables and species prevalence in Madagascar. Annual averages, by healthshed (clinic catchment area), of temperature, cumulative precipitation, relative humidity, and soil moisture from 2010–2014, with locations of community survey sites. Below each map is the Spearman correlation coefficient between healthshed-level prevalence (*n* = 22; *n* = 20 for *H. nana*) and mean climate one year before sampling, for each species and the corresponding climate variable.

### 2.3 Calibrated clinic data reveal a large hidden burden of parasitic infection

Calibrated clinic data imply that 9.77–10.88 million people in Madagascar have an intestinal parasitic infection, about 67 times the number of infections diagnosed in clinics each year (Fig. 4, Table 1). To obtain these estimates, we shifted district clinic rates on the log-odds scale to match their ESPEN prevalence tier (see Methods for details). The required adjustment grew with endemicity, multiplying the odds of infection by roughly 5 in low-, 92 in moderate-, and 395 in high-endemicity districts. In other words, clinics missed a larger share of infections in the areas where the burden was highest.

**Figure 4:**
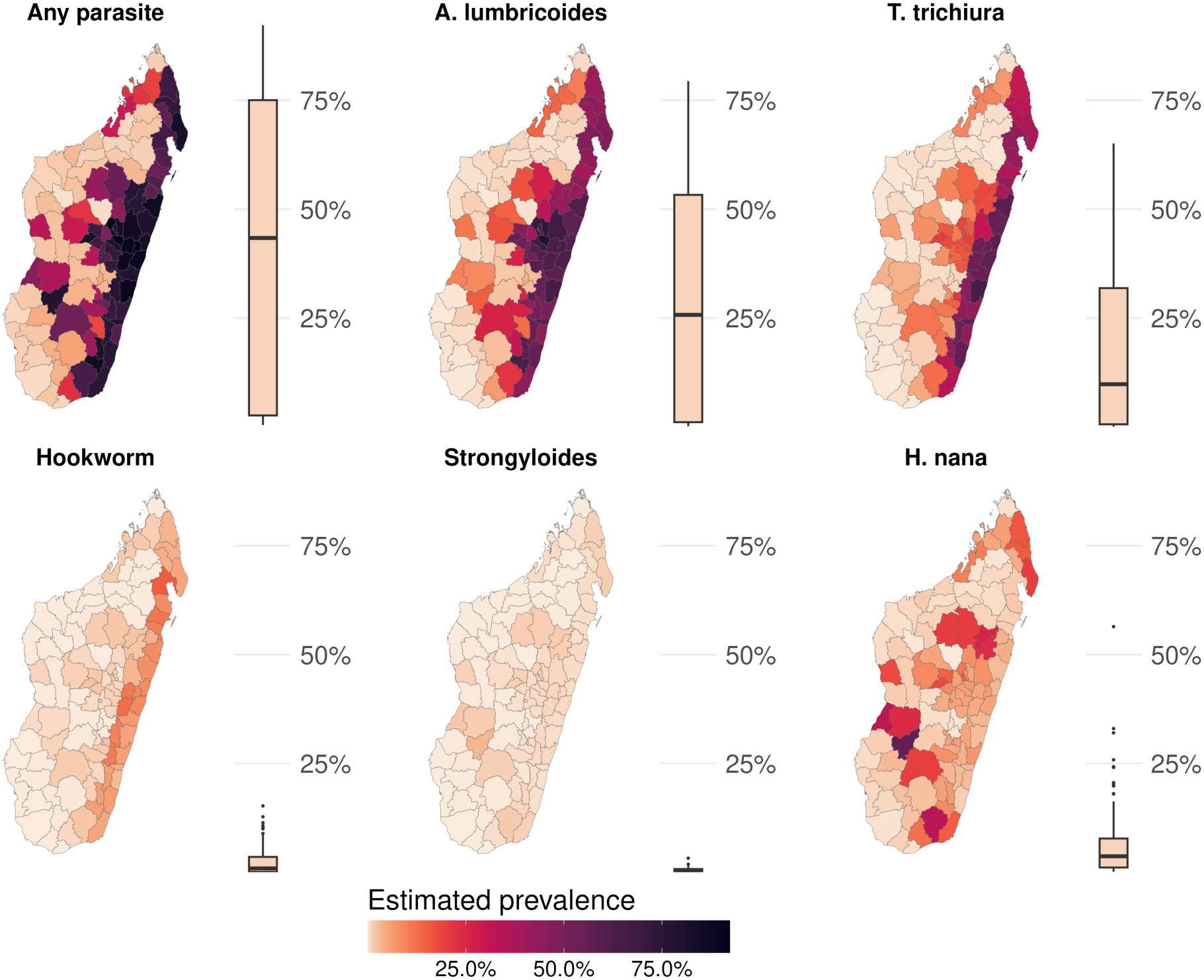
Estimated district prevalence of various intestinal parasites using calibrated clinic data. Box plots to the right of each map show the median, interquartile range, and extrema of estimated prevalence across 114 districts. Prevalence estimates are based on a combination of calibrated infection rates recorded at 2,538 clinics nationwide and extrapolated species composition based on climatology.

**Table 1:**
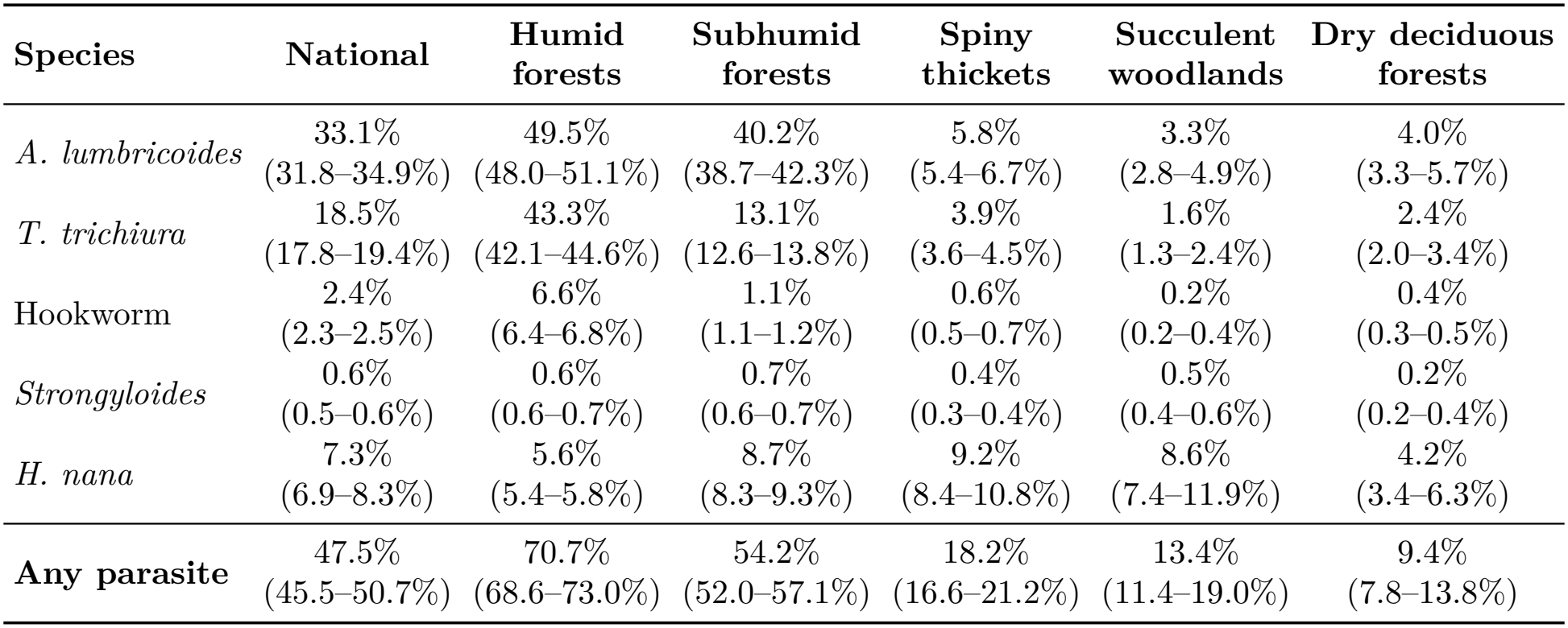
Estimated prevalence of multiple species of intestinal parasites nationally and by ecoregion in Madagascar. Estimated prevalence of intestinal parasite species in Madagascar, nationally and by ecoregion. Estimates combine data from 2,538 clinics, calibrated to ESPEN endemicity tiers, with species profiles from community surveys. Within each ESPEN tier, a range of calibration values (*α*) matched the ESPEN tiers equally well. Each estimate uses the midpoint of that range. The range in parentheses below shows the lowest and highest estimates across the range of admissible *α* values. These ranges reflect uncertainty in the clinic calibration, not sampling error, and therefore are not confidence intervals.

| **Species** | **National** | **Humid forests** | **Subhumid forests** | **Spiny thickets** | **Succulent woodlands** | **Dry deciduous forests** |
|---|---|---|---|---|---|---|
| *A. lumbricoides* | 33.1%<br>(31.8–34.9%) | 49.5%<br>(48.0–51.1%) | 40.2%<br>(38.7–42.3%) | 5.8%<br>(5.4–6.7%) | 3.3%<br>(2.8–4.9%) | 4.0%<br>(3.3–5.7%) |
| *T. trichiura* | 18.5%<br>(17.8–19.4%) | 43.3%<br>(42.1–44.6%) | 13.1%<br>(12.6–13.8%) | 3.9%<br>(3.6–4.5%) | 1.6%<br>(1.3–2.4%) | 2.4%<br>(2.0–3.4%) |
| Hookworm | 2.4%<br>(2.3–2.5%) | 6.6%<br>(6.4–6.8%) | 1.1%<br>(1.1–1.2%) | 0.6%<br>(0.5–0.7%) | 0.2%<br>(0.2–0.4%) | 0.4%<br>(0.3–0.5%) |
| *Strongyloides* | 0.6%<br>(0.5–0.6%) | 0.6%<br>(0.6–0.7%) | 0.7%<br>(0.6–0.7%) | 0.4%<br>(0.3–0.4%) | 0.5%<br>(0.4–0.6%) | 0.2%<br>(0.2–0.4%) |
| *H. nana* | 7.3%<br>(6.9–8.3%) | 5.6%<br>(5.4–5.8%) | 8.7%<br>(8.3–9.3%) | 9.2%<br>(8.4–10.8%) | 8.6%<br>(7.4–11.9%) | 4.2%<br>(3.4–6.3%) |
| **Any parasite** | 47.5%<br>(45.5–50.7%) | 70.7%<br>(68.6–73.0%) | 54.2%<br>(52.0–57.1%) | 18.2%<br>(16.6–21.2%) | 13.4%<br>(11.4–19.0%) | 9.4%<br>(7.8–13.8%) |

The estimated burden was unevenly distributed. Estimated prevalence was highest in a band running south and southeast of the capital, reaching 92.2% in Andramasina, 91.9% in Antanambao Manampotsy and 89.2% in Anosibe An’ala. In absolute numbers, undiagnosed infections were most numerous in Antananarivo (an estimated 789,000), reflecting the capital’s large population.

*A. lumbricoides* was the most widespread species, with an estimated national prevalence of 33.1% and regional prevalence as high as 49.5% in humid forests and 40.2% in subhumid forests (Fig. 4, Table 1). *T. trichiura* and hookworm were concentrated in the humid east, where their prevalence (43.3% and 6.6%, respectively) was at least three times that in any other ecoregion. *H. nana* prevalence was highest in the spiny thickets (9.2%), while estimated *Strongyloides* prevalence was below 1% in all ecoregions, with no clear geographical pattern. Because species shares were allocated based on each district’s climate similarity to the five surveyed regions (Methods), estimates were least certain in the northwest dry deciduous forest, which had no surveyed counterpart.

## 3 Discussion

There is a large hidden burden of intestinal parasitic infection in Madagascar. We estimate that roughly 10 million people are infected with at least one intestinal parasite, about 67 times what clinics diagnose on an annual basis. Most parasitic infections are mild and do not cause symptoms, which partially explains this undercount. Other factors, such as long distances to clinics, temporary road closures, and cultural norms around healthcare may be additional barriers to clinical care. Our results also suggest that underdetection increases with prevalence. This could reflect poorer access to care where prevalence is high, or greater tolerance and habituation to parasitic infection in these areas. The high clinic rates in the south-central highlands relative to their ESPEN tiers (Fig. 2C) may likewise reflect better access to care in that region. Used as a direct measure for prevalence, clinic data would put national prevalence below 1%, which could lead to underinvestment in treatment programs.

Beyond the overall burden, the geographical distribution of parasitic disease and the infecting species depend on Madagascar’s climate gradient. Species-specific prevalence is strongly associated with local climatology. The prevalence of the three main STH species is associated with increased precipitation, relative humidity, and soil moisture, which is consistent with mechanisms for increased STH survival in moist conditions. The three moisture variables are highly collinear, so STH prevalence follows a single wet-dry gradient. We find that *A. lumbricoides* is the only species whose prevalence had a significant negative association (*ρ* = *−*0.57) with temperature, which is driven by higher *A. lumbricoides* prevalence in the cooler subhumid forests compared to other STHs (Supplementary Fig. 1). This result aligns with other studies that find *A. lumbricoides* to be the STH most resistant to cold temperatures ^18^, and suggests there may be a non-linear relationship between temperature and general STH prevalence, wherein prevalence falls at hot and cold temperature extremes.

In contrast to STH prevalence patterns, *H. nana* has no environmental embryonic stage, yet we see significant negative associations with moisture variables. This could be explained by confounding of WaSH and climate variables, as *H. nana* usually spreads directly from person to person through fecal-oral contamination. In dry areas, limited water for handwashing may favor this mechanism. *H. nana* can also spread via an intermediate host such as beetles or fleas, which may survive better in dry and warm climates. *Strongyloides* prevalence was not associated with any climate variable, even though its larvae are particularly sensitive to desiccation. This likely reflects its low prevalence (below 2% in every ecoregion).

Deworming frequency in Madagascar is currently set by overall STH prevalence, regardless of which species dominate^11^. Understanding the geographic distribution of species-specific parasite burden makes more targeted treatment possible. Albendazole, the most widely administered and a highly effective medication for treating ascariasis, is appropriate in humid and subhumid forests where *A. lumbricoides* prevalence exceeds 40%. However, albendazole is less effective against trichuriasis and is not a treatment for *H. nana* infection. As such, a combined albendazole-ivermectin treatment may be more effective in the humid east coast where *T. trichiura* prevalence reaches 43%. Ivermectin is already distributed in some districts through lymphatic filariasis campaigns^31^, and the combination with albendazole can also treat *Strongyloides* infection ^32,33^. To treat *H. nana* infection in the dry southwest, WaSH interventions and administration of praziquantel, the standard medication against tapeworms, may be more effective than albendazole. Praziquantel is already given to school-age children in western Madagascar for schistosomiasis control ^12^, which could offer a channel to reach *H. nana*.

To our knowledge, this is the first study that estimates national species prevalence using clinic records in combination with climate and survey data. Where survey data were available, calibrated estimates tracked measured prevalence well (*R*^2^ = 0.85 across 20 healthsheds; Supplementary Fig. 3). Using this method, calibrated routine clinic data could act as a surveillance tool, and future survey studies could refine and update species-specific prevalence estimates^34,35^. This method can be adapted to other sub-Saharan countries where local clinic rates are calibrated to their own local survey data and climatology.

This study has several limitations. Our community surveys cover only five meaningfully distinct climatologies, which does not provide sufficient model power to disentangle the effect of WaSH and spatial variables on species prevalence from a climate response. As such, this study further establishes the association between parasite prevalence and climate, but does not determine a causal relationship. Future studies aiming to show the predictive power of climate variables and WaSH metrics on parasite prevalence will require a larger number of surveys from a more climatologically and geographically diverse sample set. In particular, we note the lack of a survey site in the dry deciduous forest of northwest Madagascar. As a result, our estimates of species prevalence in that region are the most uncertain, extrapolated from the climatologies of the five survey sites (Supplementary Fig. 2). Furthermore, our estimates of overall prevalence are calibrated to ESPEN endemicity tiers, which are themselves coarse estimates of STH-specific prevalence. While STHs remain the dominant cause of parasitic infection at the national level, their prevalence may not accurately reflect the prevalence of other parasite species such as *H. nana* or *Schistosoma mansoni*. The ranges we report reflect uncertainty in this calibration only, and do not include sampling error in the clinic rates or the ESPEN surveys. Finally, both the community surveys and ESPEN mapping rely on stool microscopy, which misses many light infections^36^, so our prevalence estimates are likely conservative.

By demonstrating both the large hidden burden of intestinal parasites and the vast differences in species prevalence across climates, this study makes the case for targeted and climate-responsive approaches to treatment programs that could improve care in Madagascar and other highly burdened countries. Targeted interventions could both reduce costs and improve the efficacy of treatment programs, better protecting vulnerable populations from downstream consequences such as anemia, stunting, and malnutrition. Our prevalence estimation framework, which relies on routine clinic records, survey data, and globally available climate data, can accommodate the different climates and parasite species of other countries beyond Madagascar. This study could thus serve as a starting point for characterizing species-specific intestinal parasite prevalence throughout sub-Saharan Africa.

## 4 Methods

### Ethics statement

The community surveys analyzed here were conducted under protocols approved by the Office for the Protection of Human Subjects at the University of California, Berkeley, CA, USA (Protocol #2007-2-3) and the Committee on the Use of Human Subjects, Office of Human Research Administration at the Harvard T.H. Chan School of Public Health (Protocols #15-2230 and #16-0166). The surveys were also reviewed and approved by the Malagasy Ministry of Health and the ethical review board at the Institut National de Santé Publique et Communautaire (INSPC; No 03/MSANP/SG/INSPC/DG/DFR). Both the HSPH IRB and the INSPC review board waived the requirement for written informed consent and approved the consent procedures described previously ^37–39^, as requiring signatures was deemed culturally inappropriate for the targeted populations. The Institutional Review Board of the Harvard T.H. Chan School of Public Health determined that the analysis of the clinic data does not constitute human subjects research (IRB21-1303). Use of the clinic data was approved by the Madagascar Ministry of Public Health through a collaborative research agreement. The analysis used monthly diagnosis counts aggregated at the clinic level, with no individual-level or identifiable information, so informed consent was not required.

### 4.1 Data Sources of Parasitic Infection

We used three sources of parasitic infection data: a community-level survey, prevalence levels from the WHO’s ESPEN portal, and records from primary care clinics across Madagascar. The following sections describe each source in detail, and a summary of data sources is given in Table 2.

**Table 2:** Summary of parasitic infection and climate data sources used.

| **Source** | **Content** | **Period** | **Unit** | **Used for** |
|---|---|---|---|---|
| Community-based surveys<sup>10</sup> | Binary infection status for *A. lumbricoides*, *T. trichiura*, hookworm, *Strongyloides* and *H. nana* by sedimentation microscopy; 3,834 people, 22 healthsheds, 5 regions | 2013–2017 | Individual, aggregated to healthshed | Climate associations, species profiles |
| Clinic records (Ministry of Health) | Monthly intestinal parasitic infection case counts | 2010–2014 | Healthshed, aggregated to district | Clinic rates |
| Expanded Special Project for the Elimination of NTDs (ESPEN) portal | STH endemicity per district | 2014 (2017 for 2 districts) | District | Burden calibration |
| ERA5-Land<sup>43</sup> | Monthly 2 m temperature, total precipitation, relative humidity and volumetric soil water layer 1 (0–7 cm); isothermality derived from 2 m temperature (aggregated from daily, population-weighted) | 2010–2017 | Healthshed (*n* = 2,538) | Climate models, species profiles |

#### 4.1.1 Community surveys

We used cleaned survey data published by Wu et al. ^10^, which tested 3,901 individuals across 31 communities. Households were randomly sampled for testing from a census of all households within the 31 communities^10^. Complete protocol details have been published elsewhere^37–39^. Fecal samples were examined for presence of *A. lumbricoides*, *T. trichiura*, hookworm, and *Strongyloides* in all 31 communities. Samples were tested for *H. nana* in 29 communities, excluding two communities in the Northeast. Following Wu et al. ^10^, we excluded 29 individuals missing age and sex information, and further excluded 38 individuals who tested positive for only *Schistosoma mansoni* or *Entamoeba coli*, leaving 3,834 individuals. For individuals with more than one fecal sample, we kept the first timepoint with a non-missing result for each species. An individual was considered positive for a species if the stool egg or larvae count was greater than zero.

We linked the survey data to the clinic data through *healthsheds*. A healthshed is defined as the catchment area of a primary health clinic, i.e. the area whose population that clinic is responsible for serving. In 2014, Madagascar had a total of 2,539 clinics, resulting in a partition of the country into the same number of catchment areas, each nested within a district. The full healthshed map was reconstructed through an iterative process with officials at the Madagascar Ministry of Public Health ^40^. The 31 communities that took part in the survey fell within 22 healthsheds and 7 districts. Each of the 22 healthsheds was also assigned one of four terrestrial ecoregions: humid forests (11), spiny thickets (4), subhumid forests (4) and succulent woodlands (3)^41^ (see Fig. 2A). Two central plateau healthsheds fell in the humid forest but were grouped with the rest of their survey cluster as subhumid forest to maintain consistency within survey clusters, as each cluster is very homogeneous in terms of climatology.

Survey-based prevalences by ecoregion were estimated as the pooled proportion of positive individuals among those tested, with Wilson 95% confidence intervals (Fig. 2D, Supplementary Table 1). This differed from the Bayesian hierarchical model (per-species logistic GLMMs with nested random effects) used by Wu et al. ^10^, but the two closely agreed at the regional level, where our pooled estimates fell within the hierarchical model’s 95% credible intervals for 24 of 25 region–species pairs (Supplementary Table 1), with *Strongyloides* in the Southeast region as the exception. The pooled proportion approach allowed for species allocation that required joint, mutually exclusive infection-category probabilities, whereas the hierarchical models estimated only single-species marginal prevalence.

#### 4.1.2 WHO Expanded Special Project for the Elimination of Neglected Tropical Diseases (ESPEN)

The WHO’s ESPEN portal provides annual estimates of STH endemicity for each administrative district in Madagascar starting in 2014. Endemicity is described by four categories: Non-endemic, Low endemicity (0–20% prevalence), Moderate endemicity (20–50% prevalence), and High endemicity (*>*50% prevalence). We used ESPEN prevalence tiers from 2014, which is the earliest available year from the portal. Two districts, Lalangina and Vohibato, were missing ESPEN data from 2014-2016, so those districts use their 2017 ESPEN prevalence level. We combined districts labeled as Non-endemic with Low-prevalence districts, resulting in three prevalence tiers: Non-endemic/Low (41 districts), Moderate (23 districts), and High (50 districts).

#### 4.1.3 Clinic data

We used monthly reported intestinal parasite cases from 2,539 primary clinics (one for each healthshed), across 114 districts, from January 2010 to December 2014. Population estimates by healthshed were based on the 2018 Madagascar census, and estimates for other years were obtained by applying an annual correction based on each healthshed’s population change rate from WorldPop ^42^. One clinic with no reports in any month was excluded, leaving 2,538 healthsheds in total.

We computed a healthshed clinic rate *r_h_*, which represented the average annual incidence rate of parasitic infection, as reported by the clinic associated with healthshed *h*. On average, clinics reported in 85% of months over the five-year period. To accommodate differences in clinic reporting frequency, we computed *r_h_* as the ratio of total clinic infections to exposed person-years from 2010–2014. Exposed person-years were defined as the annual population of healthshed *h* times the fraction of months with a clinic report during the five-year period. We assumed that individuals were diagnosed at most once with a parasitic infection in a clinic per year, allowing us to treat clinic cases as separate individuals and *r_h_* as a proxy for prevalence. We obtained a district clinic rate *r_d_* by aggregating population-weighted *r_h_* for all healthsheds in each district. The clinic district rate *r_d_* is used later to calibrate clinic rates to ESPEN tiers (Section 4.2.2).

### 4.2 Quantitative Methods

This project contains three major quantitative pipelines. The first establishes associations between climate variables and species prevalence, where we correlate healthshed-level prevalence of five intestinal parasites (*A. lumbricoides*, *T. trichiura*, hookworm, *Strongyloides*, and *H. nana*) with four measures of annual climatology (temperature, precipitation, relative humidity, and soil moisture), yielding 20 total associations (Section 4.2.1). The second pipeline estimates prevalence of generic parasitic infection by calibrating clinic incidence rates to match ESPEN prevalence tiers (Section 4.2.2). The third pipeline estimates species-specific prevalence by apportioning the estimated generic infection rate among the five parasite species, resulting in prevalence estimates for *A. lumbricoides*, *T. trichiura*, hookworm, *Strongyloides*, and *H. nana* across all 114 administrative districts in Madagascar (Section 4.2.3).

#### 4.2.1 Associations between climate and prevalence

For the climate–prevalence association analysis, we used the community surveys as our sole measure of species prevalence. We aggregated the survey data from 31 communities to the healthshed level, which yielded prevalence estimates for all five parasite species across 22 healthsheds (20 for *H. nana*). Because *H. nana* was not surveyed in two communities (Section 4.1.1), we correlated across only 20 healthsheds for *H. nana* associations. We then assigned each healthshed four measures of one-year climate means: temperature (^◦^C), relative humidity (%), soil moisture (m^3^ m^−3^), and total precipitation (mm) from daily ERA5-Land reanalysis data. ERA5-Land climate variables^43^ were aggregated to healthsheds using population-weighted means based on WorldPop data^44^, with weights accounting for both the fractional grid-cell overlap with each healthshed and the population within each cell. Climate variables were averaged over one year prior to the first date of fecal sample collection in each healthshed.

This process resulted in 20 species–climate variable pairs (five species and four climate variables), each measured at 22 healthsheds (20 for *H. nana*). Spearman correlations were calculated for each of the 20 species–climate variable pairs, and are shown in Fig. 3. Detailed scatterplots of climate–species relationships are shown in Supplementary Fig. 1.

#### 4.2.2 Clinic calibration

To estimate the true prevalence of generic parasitic infection, we used each district’s clinic rate *r_d_* (Section 4.1.3) and ESPEN prevalence tier to perform a calibration. First, we grouped districts by their ESPEN tier: 41 were Non-endemic/Low, 23 were Moderate, and 50 were High. Within each tier *k*, we applied a uniform shift *α_k_* to each district’s clinic rate *r_d_* on the logit scale:

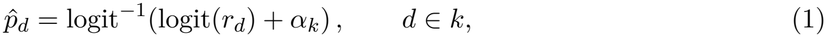

where *p̂_d_* is the calibrated prevalence of district *d*. We determined *α_k_* via a grid search that maximized the number of districts in tier *k* whose calibrated prevalence fell within the tier’s prevalence range *R_k_* (0.1–20%, 20–49% or 50–93%),

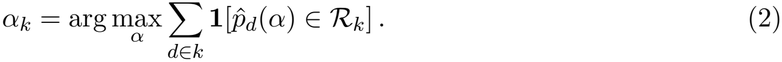

Calibrated prevalence was capped at 93% to keep district estimates plausible and to bound the otherwise open-ended range of admissible *α* for the High tier. In all three tiers, a range of *α* values satisfied the condition of maximal agreement between calibrated clinic rates and ESPEN tiers (Low: 0.091 *≤ α ≤* 2.983; Moderate: 4.393 *≤ α ≤* 4.652; High: 5.868 *≤ α ≤* 6.088). From these ranges, we used the midpoint to obtain a single prevalence estimate (*α*_Low_ = 1.537, *α*_Mod_ = 4.523, *α*_High_ = 5.978), and reported the range of prevalences obtained from using the minimum and maximum admissible *α* values.

After calibration, estimated prevalences in all 41 low-prevalence districts and all 50 high-prevalence districts fell within their corresponding tiers. Estimated prevalences in 17 of 23 moderate-prevalence districts fell within the correct 20–50% range, with three districts falling below 20% and three above 50%.

Healthshed-level generic prevalence was obtained by applying each district’s tier shift to its healthsheds’ clinic rates:

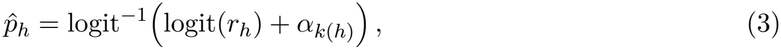

where *k*(*h*) is the ESPEN tier of the district containing healthshed *h*.

#### 4.2.3 Species allocation

The calibration gives overall prevalence in every healthshed, while the species mix is only known in the five surveyed regions (Northeast, Southeast, Southwest, Western Coast and Central Plateau). To bridge the two, we rely on the close link between species composition and climate (Section 4.2.1), and assume that each healthshed’s species mix resembles that of the surveyed regions with the most similar climate. In practice, we (i) describe each surveyed region by its species profile, i.e. the share of infected individuals in each infection category (e.g. *A. lumbricoides* only, or *A. lumbricoides* with *T. trichiura*; Supplementary Table 2), (ii) measure how close each healthshed’s climate is to that of each surveyed region, (iii) blend the five regional profiles, giving more weight to regions with closer climates, and (iv) multiply the healthshed’s overall prevalence *p̂_h_* by the blended share of each species. We describe each step below.

For step (i), we assigned each infected survey participant to one of ten mutually exclusive infection categories (each parasite alone, the three pairwise combinations of *A. lumbricoides*, *T. trichiura* and hookworm, all three together, or any other coinfection), and computed the share of infected individuals in each category for each surveyed region (Supplementary Table 2).

To measure climate similarity in step (ii), for each healthshed *h* we calculated a four-dimensional climate vector:

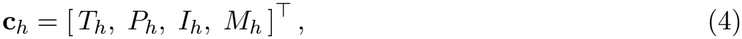

where *T_h_* is the mean annual temperature, *P_h_* is mean annual cumulative precipitation, *I_h_* is mean annual isothermality, and *M_h_* is mean annual soil moisture. All variables were derived from ERA5-Land data over 2010–2014 to match the timing of the clinic data. Isothermality was calculated from ERA5-Land 2 m temperature as the mean diurnal temperature range divided by the annual temperature range, multiplied by 100^45^. Nineteen healthsheds missing ERA5-Land climate data borrowed climate data from their nearest geographical neighbor, using polygon centroid distance.

Each variable *v* was then standardized to a z-score using its mean and standard deviation across healthsheds:

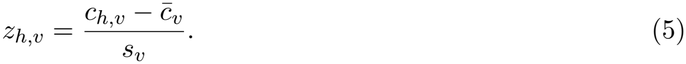

The climate vector of each reference region *j*, **z***_j_*, was defined as the mean of the standardized climate vectors of its surveyed healthsheds. For each healthshed *h*, we computed its Euclidean climate distance to reference region *j*, *D_h,j_*:

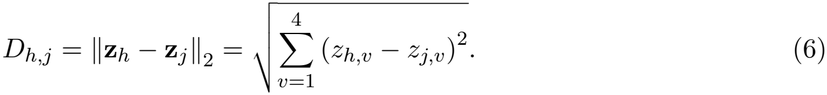

To blend the regional profiles in step (iii), we computed a weight for each reference region from the five climate distances at each healthshed, using inverse-distance weighting with power 2:

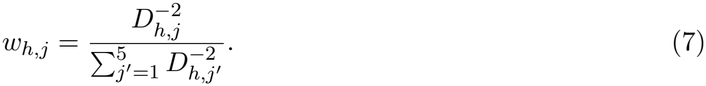

Twenty of the 22 surveyed healthsheds kept their own region’s species profile; the two Northeast healthsheds whose communities were not tested for *H. nana* received blended profiles in the same way as unsurveyed healthsheds. No healthshed had a climate vector identical to that of a reference region (*D_h,j_ >* 0 for all *h, j*), so all weights were defined. We then used the weights ***w****_h_* to determine each healthshed’s species profile ***π****_h_* as a weighted blend of the five reference region profiles:

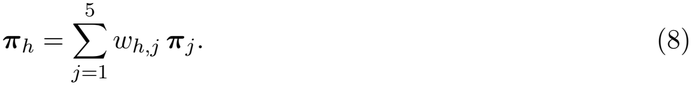

For example, a healthshed that was climatically very similar to the Northeast reference region borrowed heavily from the Northeast’s species profile, and a healthshed that had an equal climate distance to both the Northeast and Central Plateau borrowed equally from those regions’ species profiles. Supplementary Fig. 2 shows each healthshed’s climate distance to the five reference regions and a confidence rank of species profile based on this distance.

Finally (step iv), prevalence of species *s* in healthshed *h* was calculated as:

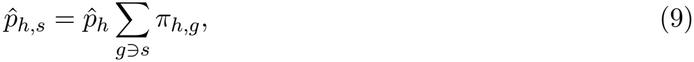

where *g* indexes the mutually exclusive infection categories in the species profile (e.g., *A. lumbricoides* only, *A. lumbricoides* + *T. trichiura*). The infection categories are given in Supplementary Table 2. In many districts, coinfection was common, particularly combinations of *A. lumbricoides*, *T. trichiura* and hookworm. Single-species prevalence for these three species included coinfected individuals, so species prevalences may (and in fact should) sum to more than the total. Nationally, the four STH species sum to 1.15 times overall prevalence. Because coinfections involving *Strongyloides* or *H. nana* were dropped, their individual prevalence estimates are lower bounds. Because *p̂_h_* was calibrated against ESPEN STH tiers, applying it to *H. nana* assumed clinics detected *H. nana* at the same rate as STHs. We could not test this, so *H. nana* estimates should be read as approximate.

## Data availability

The routine clinic data used in this study were provided under data-sharing agreements with the Madagascar Ministry of Public Health and are not publicly available. Access to these data is subject to approval by the data custodians. Satellite and reanalysis products used in the analysis are publicly available from the Copernicus Climate Data Store. Study protocols for each of the survey studies have been previously published ^37–39^. De-identified individual-level participant data (age, sex, and intestinal parasite counts), metadata describing all variables, and all code used for cleaning has been previously published ^10^. ESPEN endemicity data is available publicly online at https://espen.afro.who.int/maps-data/countries/madagascar#sth--data.

## Code availability

Code to process climate data, conduct statistical analyses, develop prevalence estimates, and produce all figures and tables is available on GitHub: https://github.com/rebeccafbowers/reb740-intestinal-parasites.

## Data Availability

The routine clinic data used in this study were provided under data-sharing agreements with the Madagascar Ministry of Public Health and are not publicly available. Access to these data is subject to approval by the data custodians. Satellite and reanalysis products used in the analysis
are publicly available from the Copernicus Climate Data Store. Study protocols for each of the survey studies have been previously published (Golden et al. 2017, 2019, 2020). De-identified individual-level participant data (age, sex, and intestinal parasite counts), metadata describing all variables, and all code used for cleaning has been previously published (Wu et al. 2026). ESPEN endemicity data is available publicly online.

https://espen.afro.who.int/maps-data/countries/madagascar#sth--data

https://github.com/smwu/mada-intestinal-parasites-prev

https://cds.climate.copernicus.eu/

## Acknowledgements

We thank the Madagascar Ministry of Public Health and collaborating partners for data access, guidance, and interpretation.

## Supplementary Tables and Figures

**Supplementary Figure 1:**
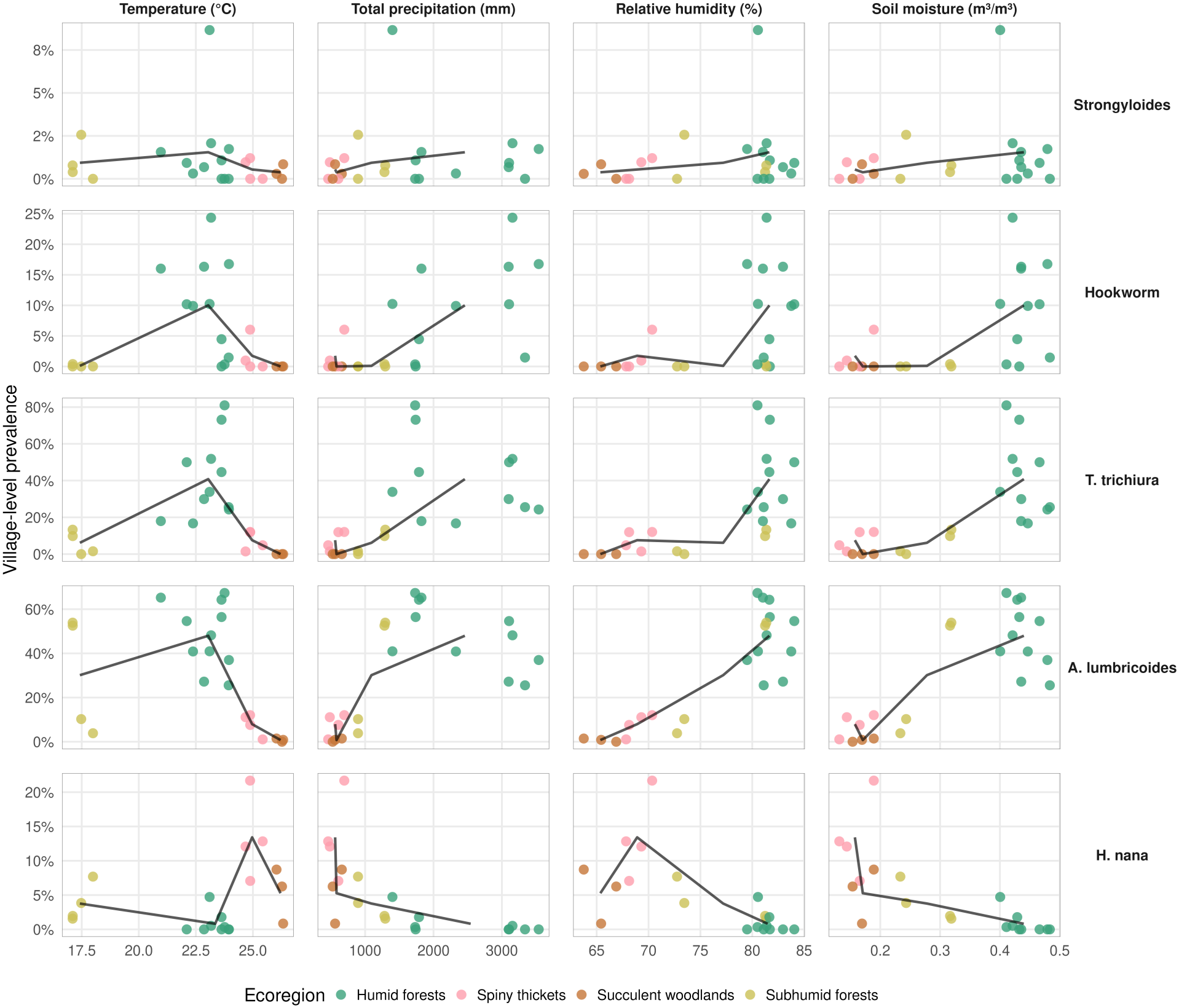
Scatterplots of climate-prevalence relationships across species and climate covariate, grouped by ecoregion. The *x*-axes, from left to right, give mean annual temperature (^◦^C), total precipitation (mm), relative humidity (%), and soil moisture (m^3^/m^3^). The *y*-axes give prevalence of each species listed at the right. Each mark represents one healthshed (*n* = 20 for *H. nana*, *n* = 22 otherwise). Healthshed markers are colored by ecoregion, and the black line connects ecoregion means.

**Supplementary Figure 2:**
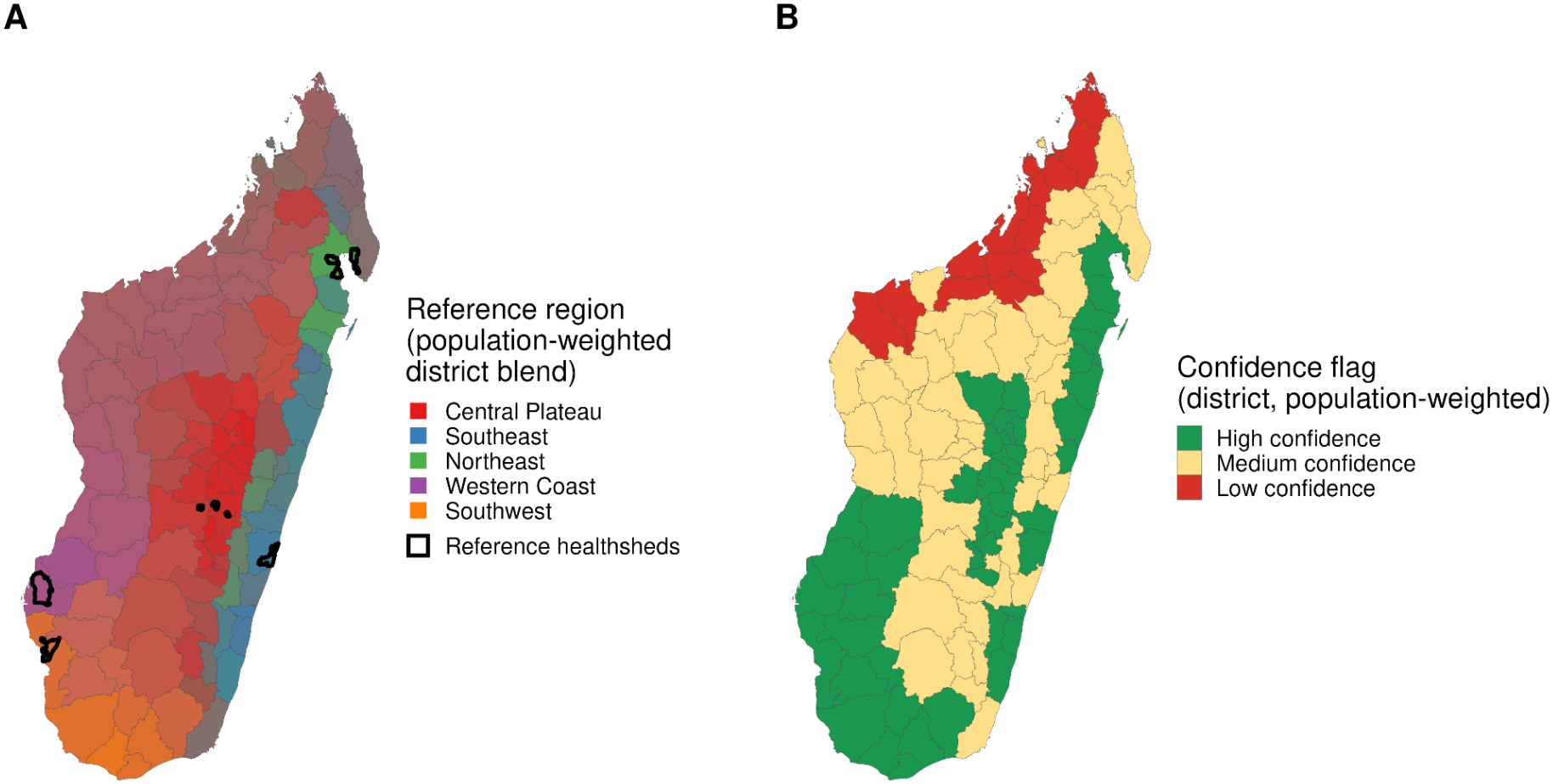
District-level climate distances to reference regions and associated confidence flags. (A) District-level climate distance to 5 reference regions, with contributing healthsheds outlined in black. Each district’s color represents the blend of climate profiles from the reference set most similar to its own climate profile. (B) District-level confidence flags based on each district’s nearest climate distance, *D*^∗^, to one of the five reference regions. High confidence is defined as *D*^∗^ *<* 1, corresponding to at most half a standard-deviation (SD) off per variable on average; medium confidence is defined as 1 *< D*^∗^ *<* 2, corresponding to at most a full SD off per variable on average; and low confidence if *D*^∗^ *>* 2, corresponding to at least a SD off per variable on average.

**Supplementary Figure 3:**
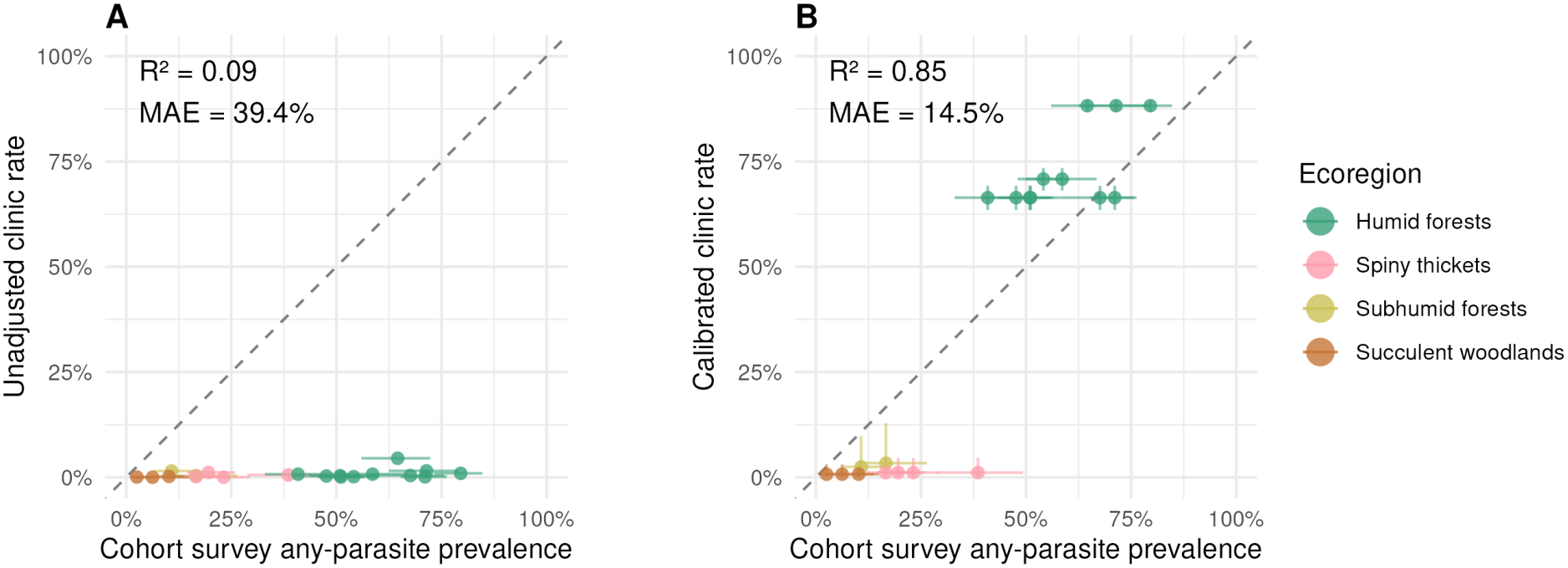
Validation of estimated prevalence from calibrated clinic rates against survey-measured generic intestinal parasite prevalences. Scatterplots of survey-measured prevalence (*x*-axis) against unadjusted (A) and calibrated (B) clinic rates across 20 healthsheds. Two of the 22 surveyed healthsheds had no clinic reports during 2010–2014 and were excluded. Calibrated values are the calibrated prevalence of each healthshed’s district. Vertical bars represent lower and upper bounds of prevalence calculated by using minimum and maximum admissible *α* values in each tier, and horizontal bars represent 95% Wilson CIs. Dot color corresponds to ecoregion. The coefficient of determination (*R*^2^) and mean absolute error (MAE) are reported for both comparisons.

**Supplementary Table 1:**
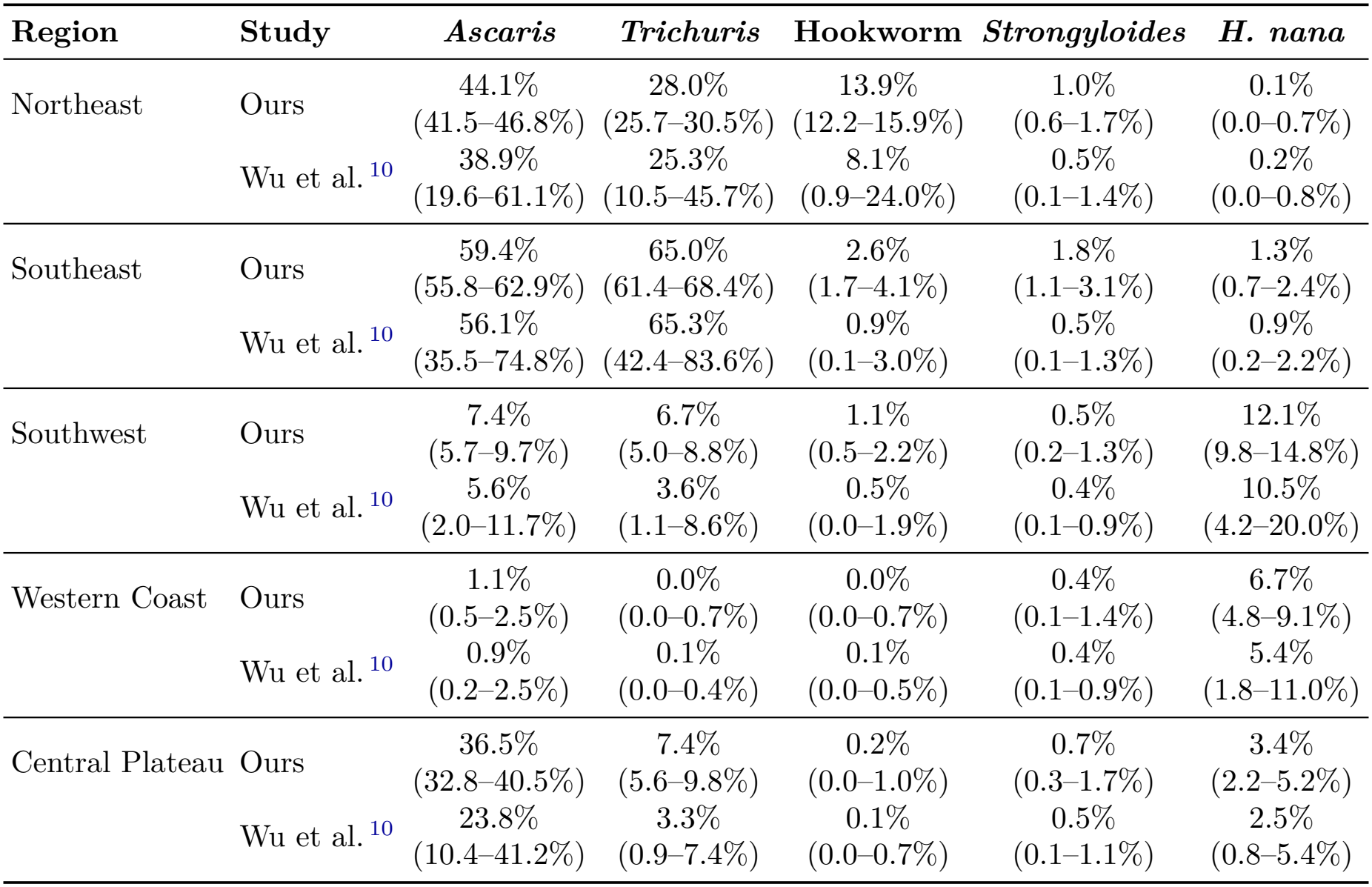
Comparison between pooled-proportion (this study) and hierarchical (Wu et al.) modeling approaches for prevalence by survey region. For each of the five study regions in Wu et al. ^10^, we compare prevalence estimates and 95% intervals from hierarchical Bayesian modeling (credible intervals) with those from the pooled-proportion approach used in this study (Wilson confidence intervals). Aggregated at the regional level, all pooled-proportion estimates fall within the 95% credible intervals of the hierarchical models, with the exception of *Strongyloides* in the Southeast. The Central Plateau *Trichuris* estimate lies at the upper bound of its interval.

| **Region** | **Study** | ***Ascaris*** | ***Trichuris*** | **Hookworm** | ***Strongyloides*** | ***H. nana*** |
|---|---|---|---|---|---|---|
| Northeast | Ours | 44.1%<br>(41.5–46.8%) | 28.0%<br>(25.7–30.5%) | 13.9%<br>(12.2–15.9%) | 1.0%<br>(0.6–1.7%) | 0.1%<br>(0.0–0.7%) |
|  | Wu et al. <sup>10</sup> | 38.9%<br>(19.6–61.1%) | 25.3%<br>(10.5–45.7%) | 8.1%<br>(0.9–24.0%) | 0.5%<br>(0.1–1.4%) | 0.2%<br>(0.0–0.8%) |
| Southeast | Ours | 59.4%<br>(55.8–62.9%) | 65.0%<br>(61.4–68.4%) | 2.6%<br>(1.7–4.1%) | 1.8%<br>(1.1–3.1%) | 1.3%<br>(0.7–2.4%) |
|  | Wu et al. <sup>10</sup> | 56.1%<br>(35.5–74.8%) | 65.3%<br>(42.4–83.6%) | 0.9%<br>(0.1–3.0%) | 0.5%<br>(0.1–1.3%) | 0.9%<br>(0.2–2.2%) |
| Southwest | Ours | 7.4%<br>(5.7–9.7%) | 6.7%<br>(5.0–8.8%) | 1.1%<br>(0.5–2.2%) | 0.5%<br>(0.2–1.3%) | 12.1%<br>(9.8–14.8%) |
|  | Wu et al. <sup>10</sup> | 5.6%<br>(2.0–11.7%) | 3.6%<br>(1.1–8.6%) | 0.5%<br>(0.0–1.9%) | 0.4%<br>(0.1–0.9%) | 10.5%<br>(4.2–20.0%) |
| Western Coast | Ours | 1.1%<br>(0.5–2.5%) | 0.0%<br>(0.0–0.7%) | 0.0%<br>(0.0–0.7%) | 0.4%<br>(0.1–1.4%) | 6.7%<br>(4.8–9.1%) |
|  | Wu et al. <sup>10</sup> | 0.9%<br>(0.2–2.5%) | 0.1%<br>(0.0–0.4%) | 0.1%<br>(0.0–0.5%) | 0.4%<br>(0.1–0.9%) | 5.4%<br>(1.8–11.0%) |
| Central Plateau | Ours | 36.5%<br>(32.8–40.5%) | 7.4%<br>(5.6–9.8%) | 0.2%<br>(0.0–1.0%) | 0.7%<br>(0.3–1.7%) | 3.4%<br>(2.2–5.2%) |
|  | Wu et al. <sup>10</sup> | 23.8%<br>(10.4–41.2%) | 3.3%<br>(0.9–7.4%) | 0.1%<br>(0.0–0.7%) | 0.5%<br>(0.1–1.1%) | 2.5%<br>(0.8–5.4%) |

**Supplementary Table 2:** Shares of infection categories among generic parasitic infections in survey reference regions. Column labels give the five reference regions from the community surveys, and rows labels give 10 mutually exclusive infection patterns. Values in each cell give percent of infected individuals demonstrating the associated infection pattern out of all infected individuals in each reference region. Columns sum to 100%.

| **Infection category** | **Central Plateau**<br>(Subhumid forests) | **Northeast**<br>(Humid forests) | **Southeast**<br>(Humid forests) | **Southwest**<br>(Spiny thickets) | **Western Coast**<br>(Succulent woodlands) |
|---|---|---|---|---|---|
| *Ascaris* only | 73.4 | 23.7 | 15.4 | 19.7 | 12.3 |
| *Trichuris* only | 4.2 | 20.1 | 21.3 | 14.8 | 0 |
| Hookworm only | 0 | 6 | 0.8 | 2.7 | 0 |
| *Strongyloides* only | 0.7 | 0.9 | 0.4 | 0.9 | 4.9 |
| *H. nana* only | 4.9 | 0.2 | 0 | 41.3 | 80.2 |
| *Ascaris* & *Trichuris* | 12.6 | 27.2 | 56.9 | 6.3 | 0 |
| *Ascaris* & Hookworm | 0 | 2.9 | 0.4 | 0 | 0 |
| *Trichuris* & Hookworm | 0 | 2.9 | 0.9 | 0.9 | 0 |
| *Ascaris* & *Trichuris* & Hookworm | 0 | 14.9 | 0.8 | 0 | 0 |
| Other coinfection | 4.2 | 1.3 | 3.2 | 13.5 | 2.5 |

